# Astigmatic Correction and Visual Recovery After Keratorefractive Lenticule Extraction With Image-Guided VISUMAX 800 or Uncompensated VISUMAX 500

**DOI:** 10.64898/2026.11.29.26369208

**Authors:** Hanyu Jiang, Chen Li, Jing Zhang, Yang Jiang, Yuehua Zhou

**Affiliations:** Department of Ophthalmology, Peking Union Medical College Hospital, Chinese Academy of Medical Sciences and Peking Union Medical College, Beijing 100730, China; Key Laboratory of Ocular Fundus Diseases, Chinese Academy of Medical Sciences, Beijing 100730, China; Eight-Year Medical Doctor Program, Chinese Academy of Medical Sciences and Peking Union Medical College, Beijing 100730, China; Beijing Ming Vision and Ophthalmology, Dongcheng District, Beijing 100730, China; Beijing Key Laboratory of Fundus Diseases Intelligent Diagnosis & Drug/Device Development and Translation, Beijing 100730, China; Eye School of Chengdu University of Traditional Chinese Medicine, Chengdu, Sichuan, China; Tianjin Huaxia Eye Hospital, Tianjin, China

## Abstract

**Purpose:** To determine whether automatic iris registration improves astigmatic correction with keratorefractive lenticule extraction (KLEx) and compare visual recovery and refractive stability between image-guided VISUMAX 800 and uncompensated VISUMAX 500.

**Design:** Retrospective comparative cohort study.

**Methods:** Eyes with preoperative manifest cylinder ≥1.00 D treated with image-guided VISUMAX 800 (OcuLign Auto; 161 eyes, 100 patients), uncompensated VISUMAX 500 (244 eyes, 149 patients), or manually marked VISUMAX 800 (277 eyes, 152 patients) were compared at 1 day, 1 week, 1 month, and 3 months using generalized estimating equations and overlap weighting for baseline standardization.

**Results:** Preoperative astigmatism differed between image-guided VISUMAX 800 and VISUMAX 500 (1.57 vs 1.83 D; *P* = .001) and was balanced after overlap weighting (1.74 vs 1.74 D; all standardized mean differences ≤0.003). At 3 months, residual astigmatism ≤0.50 D occurred in 91.3% versus 84.0% (*P* = .041; weighted difference, +5.6 percentage points [95% CI, −2.1 to 12.6]), and >0.75 D in 1.2% versus 5.7% (*P* = .028; weighted, −4.7 [−8.7 to −0.2]). Accuracy gains widened with preoperative astigmatism: 91.8% versus 91.1% for 1.00 to <2.00 D (*P* = .83) and 89.7% versus 71.3% for ≥2.00 D (*P* = .025; weighted, +19.7 [5.1 to 34.5]), with smaller absolute angle of error (1.9° vs 3.3°; *P* = .023). Manually marked VISUMAX 800 reached ≤0.50 D in 73.8% of ≥2.00 D eyes, matching VISUMAX 500 (*P* = .73) and trailing image guidance (*P* = .036; three-group weighted, +16.0 [0.3 to 29.1]). Image guidance yielded better uncorrected distance visual acuity (UDVA) at every visit (all *P* ≤ .002; 3-month ≥20/16: 65.2% vs 47.1%, weighted +22.6 [11.1 to 33.8]). Spherical equivalent changed >0.50 D between 1 and 3 months in 0/161 versus 23/244 eyes (9.4%; *P* < .001; weighted, −7.4 [−11.1 to −4.4]). UDVA and 1-to-3-month stability advantages persisted in 1.00 to <2.00 D eyes (all *P* ≤ .002). No eye lost ≥2 lines of corrected distance visual acuity.

**Conclusions:** After baseline standardization, image-guided VISUMAX 800 reduced residual astigmatism >0.75 D overall, substantially improved accuracy for ≥2.00 D astigmatism—unmatched by same-platform manual marking—and improved UDVA from day 1 and 1-to-3-month refractive stability across all ≥1.00 D eyes, supporting its preference for KLEx in astigmatic eyes ≥1.00 D.

## Introduction

Keratorefractive lenticule extraction (KLEx) removes a stromal lenticule through a small incision and is widely used to correct myopia and myopic astigmatism. Astigmatic correction with first-generation KLEx (VISUMAX 500) has been less accurate than with laser in situ keratomileusis (LASIK). A meta-analysis of 17 studies and 1985 eyes found a tendency toward undercorrection with KLEx, with a lower correction index and a larger difference vector than LASIK in eyes with preoperative astigmatism of 2.00 D or less.^1^ In a prospective comparison, KLEx resulted in greater residual astigmatism and absolute angle of error than femtosecond laser-assisted LASIK, with less consistent treatment alignment.^2^

Accurate astigmatic correction requires alignment of the treatment axis with the astigmatic axis. Cyclotorsion occurs when patients move from the seated position during refraction to the supine position for surgery, averaging 2° to 4° and reaching 17.5°.^3–5^ Rotation exceeds 10° in 8% of eyes.^6^ Residual astigmatism caused by axis misalignment is proportional to the magnitude of astigmatism being corrected.^7,8^ Excimer laser platforms use iris registration to compensate automatically for cyclotorsion during surgery.^5^ VISUMAX 500 has no such function, and compensation requires preoperative manual limbal marking. Manual marking improved astigmatic correction in 2 comparative studies,^9,10^ but a contralateral-eye study of high astigmatism found no difference.^11^ KLEx has therefore lacked reliable cyclotorsion compensation.

VISUMAX 800 incorporates improvements in laser scanning, centration, and rotational alignment.^12,13^ OcuLign Auto registers the iris against a preoperative reference image and automatically rotates the treatment pattern, without corneal marking.^14^ Two meta-analyses comparing VISUMAX 800 and VISUMAX 500 found similar proportions of eyes with residual astigmatism ≤0.50 D.^15,16^ The VISUMAX 800 groups in the included studies, however, used corneal marking, did not use OcuLign, or did not report the alignment method.^17–19^ These findings do not address automatic iris registration. Kim and Chung compared VISUMAX 800 with OcuLign and VISUMAX 500 and found better astigmatic correction with VISUMAX 800.^20^ Their study included only right eyes with 3.00 to 5.00 D of preoperative astigmatism and compared the 2 platforms as a whole, preventing separation of the contribution of automatic iris registration from other platform improvements. Whether automatic iris registration improves astigmatic correction with KLEx across the more common clinical range beginning at 1.00 D remains unanswered.

We compared image-guided VISUMAX 800 using OcuLign Auto automatic iris registration with uncompensated VISUMAX 500 in eyes with preoperative astigmatism ≥1.00 D. Astigmatic correction, uncorrected distance visual acuity, and refractive stability were assessed at 1 day, 1 week, 1 month, and 3 months after surgery. Eyes treated on the same VISUMAX 800 platform with manual marking and without automatic registration served as a reference to distinguish the contribution of automatic registration from other platform improvements. The study examined whether automatic iris registration improves the accuracy of astigmatic correction with KLEx, whether the benefit increases with preoperative astigmatism, and whether visual recovery and refractive stability differ between the groups.

## Methods

### Study Design and Patients

This single-center retrospective cohort study included patients treated with VISUMAX 500 from March to September 2025, manually marked VISUMAX 800 from December 2025 to March 2026, and image-guided VISUMAX 800 from March to May 2026. Eligible eyes had preoperative astigmatism ≥1.00 D on manifest refraction, underwent KLEx, and had manifest refraction and visual acuity records at 1 day, 1 week, 1 month, and 3 months after surgery. Both eyes were included when eligible. Surgical eligibility criteria were age 16 to 56 years, myopic sphere up to −10.00 D, astigmatism up to 5.00 D, refractive change ≤0.50 D per year during the preceding 2 years, and a predicted residual stromal bed thickness ≥250 µm. Exclusion criteria were keratoconus or suspected keratoconus, active ocular surface inflammation, severe dry eye, glaucoma, uveitis, cataract, previous ocular surgery, and systemic disease affecting wound healing. The same surgical and optometry teams treated all 3 groups using the same refraction protocol, nomogram, and postoperative medication regimen. The study adhered to the Declaration of Helsinki and was approved by the institutional ethics committee. Informed consent was obtained from all patients.

### Surgical Procedure

In the image-guided group, preoperative iris images acquired with the IOLMaster 700 (Carl Zeiss Meditec) served as the reference. After suction was established, OcuLign Auto registered the iris in the supine position against the seated reference image and automatically rotated the entire treatment pattern by the measured cyclotorsion angle before laser delivery. No corneal marks were placed. In the manual-marking group, the limbus was marked at 0° and 180° at the slit lamp with the patient seated. After suction was established, the surgeon compared the corneal marks with the eyepiece reticle and rotated the treatment pattern by the corresponding angle before laser delivery. No marks were placed in the VISUMAX 500 group. All 3 groups used an optical zone diameter of 6.0 to 6.8 mm, cap thickness of 100 to 110 µm, cap diameter of 7.1 to 7.6 mm, and a 2.0-mm incision at 90°. The programmed cylinder was based on manifest refraction, with reference to autorefraction and cycloplegic refraction. Target spherical equivalent was +0.25 D in patients younger than 30 years and plano in those aged 30 years or older. Postoperative treatment comprised gatifloxacin 0.3% 4 times daily for 7 days; loteprednol etabonate 0.5% 4 times daily for 7 days, then tapered and discontinued on day 16; sodium hyaluronate 0.1% 4 times daily for 1 to 3 months; and bovine basic fibroblast growth factor eye drops for 10 days.

### Examinations and Outcome Measures

Uncorrected distance visual acuity (UDVA) and corrected distance visual acuity (CDVA) were recorded in decimal notation and converted to logarithm of the minimum angle of resolution (logMAR) for calculation of mean values. Outcomes were reported in the standard format for refractive surgery, including cumulative UDVA, postoperative UDVA relative to preoperative CDVA, change in CDVA, attempted versus achieved spherical equivalent correction, spherical equivalent accuracy and stability, residual astigmatism, and astigmatic vector analysis (Supplemental Figures 1-3).^21,22^ Refractive astigmatism before surgery and at 3 months was also displayed on double-angle plots (Supplemental Figure 4). The efficacy index was the ratio of UDVA at 3 months to preoperative CDVA, and the safety index was the ratio of CDVA at 3 months to preoperative CDVA. Accuracy of astigmatic correction was assessed from the proportion of eyes with residual astigmatism ≤0.50 D at 3 months, and refractive stability from the change in spherical equivalent between 1 and 3 months. Astigmatic vector analysis used the Alpins method, with preoperative manifest astigmatism as the target-induced astigmatism, to calculate surgically induced astigmatism, difference vector, correction index, and angle of error.^7^ Results were reported for all eyes and for the preoperative astigmatism subgroups of 1.00 to <2.00 D and ≥2.00 D. The rotation actually applied to the treatment pattern was recorded in both VISUMAX 800 groups. The residual astigmatism that this rotation would have produced without compensation was calculated as 2 × programmed cylinder magnitude × sin(rotation angle).^7^

### Statistical Analysis

Categorical variables are presented as numbers and percentages, and continuous variables as means ± standard deviations. Eye-level between-group comparisons used generalized estimating equations with clustering by patient to account for correlation between fellow eyes. Patient-level permutation tests were used when a group had no events or no nonevents. Age and sex were compared at the patient level with the *t* test and χ² test. The comparison between image-guided VISUMAX 800 and VISUMAX 500 was additionally standardized using overlap weighting for age, sex, preoperative astigmatism magnitude and axis category, spherical equivalent, central corneal thickness, preoperative CDVA, and laterality. Standardized between-group differences and 95% confidence intervals, obtained with 10 000 patient-level bootstrap resamples, are presented in the tables. A *P* value <.05 was considered statistically significant. Analyses were performed with R version 4.5 and Python version 3.10.

## Results

### Study Population

The image-guided VISUMAX 800 group included 161 eyes of 100 patients, the VISUMAX 500 group 244 eyes of 149 patients, and the manually marked VISUMAX 800 group 277 eyes of 152 patients. Preoperative astigmatism was ≥2.00 D in 39, 87, and 107 eyes, respectively. Age, sex, preoperative spherical equivalent, central corneal thickness, keratometry, and optical zone diameter were similar between the image-guided and VISUMAX 500 groups, whereas preoperative astigmatism was lower in the image-guided group (1.57 ± 0.64 D vs 1.83 ± 0.61 D; *P* = .001). After overlap weighting, all measured baseline characteristics between these 2 groups were closely balanced (weighted mean preoperative astigmatism, 1.74 D vs 1.74 D; all absolute standardized mean differences ≤0.003; Table 1). Patients in the manual-marking group were younger (21.4 ± 6.2 years; *P* < .001), more often male (69.7%; *P* < .001), and had higher preoperative astigmatism (1.86 ± 0.76 D; *P* < .001 vs image-guided; Table 1).

**Table 1.** Baseline Characteristics of the Three Groups.

| **Characteristic** | **Image-Guided VISUMAX 800** | **Uncompensated VISUMAX 500** | **Manually Marked VISUMAX 800** | **P Value, Image-Guided vs VISUMAX 500** | **P Value, Image-Guided vs Manually Marked** | **Overlap-Weighted, Image-Guided vs VISUMAX 500 (\|SMD\|)** |
|  | 161 eyes of 100 patients | 244 eyes of 149 patients | 277 eyes of 152 patients |  |  |  |
|---|---|---|---|---|---|---|
| Age, y | 28.4 ± 7.5 | 27.4 ± 7.8 | 21.4 ± 6.2 | .28 | <.001 | 27.8 vs 27.8 (<0.001) |
| Male sex, No. (%) | 44/100 (44.0%) | 60/149 (40.3%) | 106/152 (69.7%) | .56 | <.001 | 43.5% vs 43.5% (0.001) |
| Sphere, D | −4.71 ± 1.71 | −4.90 ± 1.78 | −4.45 ± 1.82 | .38 | .23 | — |
| Astigmatism, D | 1.57 ± 0.64 | 1.83 ± 0.61 | 1.86 ± 0.76 | .001 | <.001 | 1.74 vs 1.74 (0.003) |
| 1.00 to <2.00 D, No. (%) | 122/161 (75.8%) | 157/244 (64.3%) | 170/277 (61.4%) |  |  | — |
| ≥2.00 D, No. (%) | 39/161 (24.2%) | 87/244 (35.7%) | 107/277 (38.6%) |  |  | — |
| With-the-rule astigmatism, No. (%) | 147/161 (91.3%) | 221/244 (90.6%) | 273/277 (98.6%) | .84 | .013 | 90.0% vs 90.0% (<0.001) |
| Spherical equivalent, D | −5.50 ± 1.73 | −5.81 ± 1.76 | −5.39 ± 1.83 | .14 | .61 | −5.64 vs −5.64 (<0.001) |
| Central corneal thickness, µm | 550 ± 30 | 550 ± 31 | 554 ± 33 | .95 | .35 | 551 vs 551 (<0.001) |
| Mean keratometry, D | 43.71 ± 1.58 | 43.66 ± 1.41 | 43.50 ± 1.48 | .80 | .31 | — |
| Optical zone diameter, mm | 6.52 ± 0.14 | 6.49 ± 0.15 | 6.53 ± 0.15 | .14 | .76 | — |

Values are mean ± SD or No. (%). Age and sex are reported per patient; all other characteristics are reported per eye. Astigmatism is the magnitude of the manifest refractive cylinder. With-the-rule astigmatism was defined as a minus-cylinder axis within 30° of the horizontal meridian. Age and sex were compared with the t test and the χ<sup>2</sup> test; per-eye characteristics were compared with generalized estimating equations that accounted for the correlation between the 2 eyes of a patient. Overlap-weighted values show baseline balance between the image-guided VISUMAX 800 and VISUMAX 500 groups across all 8 propensity model covariates (including preoperative corrected distance visual acuity, weighted mean −0.012 vs −0.012 logMAR [|SMD| = 0.001], and laterality, right eye 45.7% vs 45.7% [|SMD| < 0.001]); dashes indicate variables not entered separately in the propensity model. SMD = standardized mean difference.

### Accuracy of Astigmatic Correction

At 3 months, residual astigmatism ≤0.50 D was achieved in 91.3% (147/161) of image-guided eyes and 84.0% (205/244) of VISUMAX 500 eyes (*P* = .041; overlap-weighted difference, +5.6 percentage points [95% CI, −2.1 to 12.6]; Table 2, Figure 1). Residual astigmatism >0.75 D occurred in 1.2% (2/161) and 5.7% (14/244), respectively, remaining lower with image guidance after baseline weighting (*P* = .028; weighted difference, −4.7 percentage points [95% CI, −8.7 to −0.2]). The difference increased with preoperative astigmatism. Among eyes with 1.00 to <2.00 D of preoperative astigmatism, 91.8% (112/122) and 91.1% (143/157) achieved residual astigmatism ≤0.50 D (*P* = .83; weighted difference, −0.6 percentage points [95% CI, −7.8 to 7.3]); among those with ≥2.00 D, the proportions were 89.7% (35/39) and 71.3% (62/87), respectively (*P* = .025; weighted difference, +19.7 percentage points [95% CI, 5.1 to 34.5]).

**FIGURE 1.**
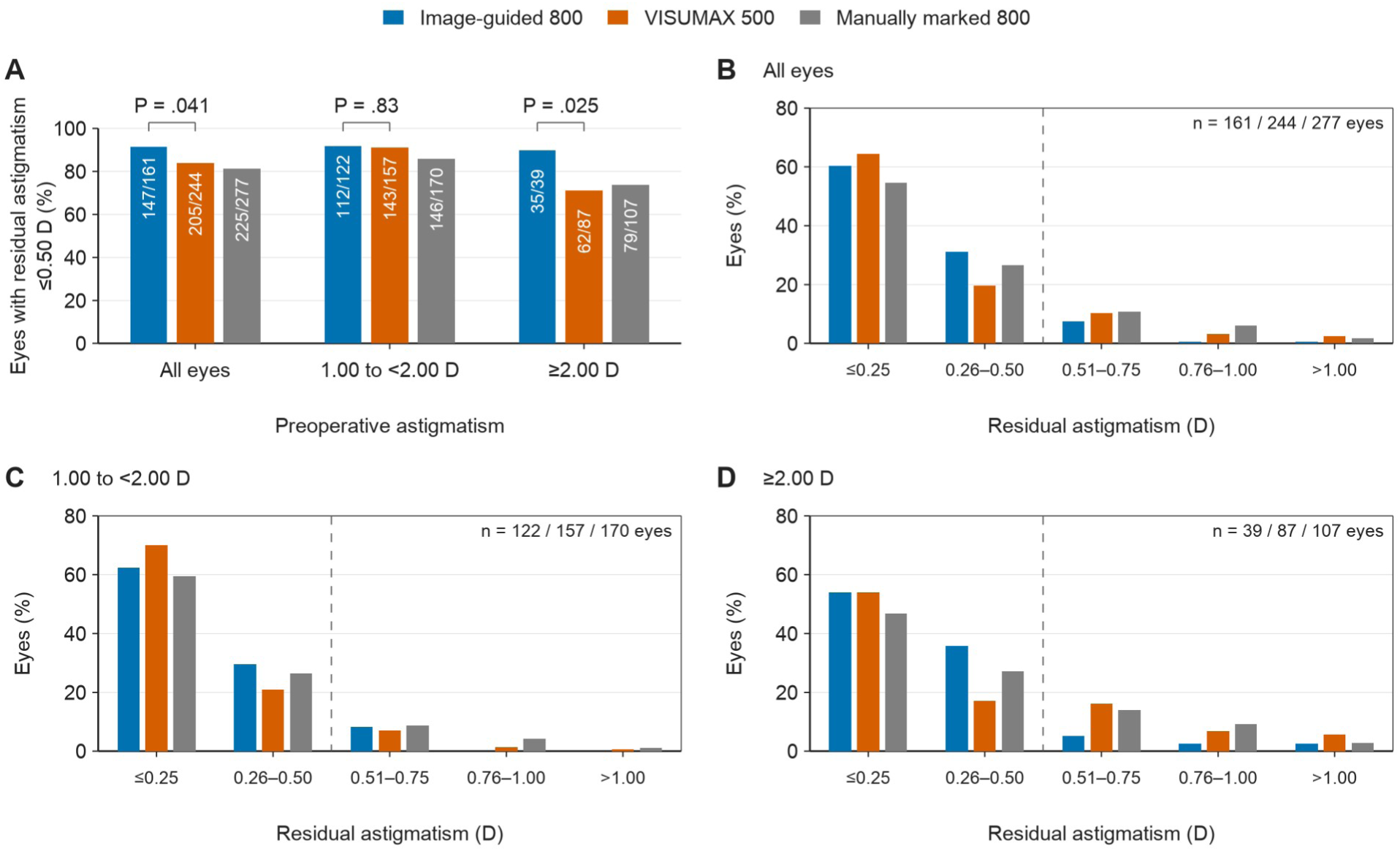
Residual astigmatism 3 months after keratorefractive lenticule extraction with the image-guided VISUMAX 800, the uncompensated VISUMAX 500, and the manually marked VISUMAX 800. (A) Percentage of eyes with residual astigmatism of 0.50 D or less in all eyes and according to preoperative astigmatism. Numbers within the bars are the eyes with residual astigmatism of 0.50 D or less and the total number of eyes; *P* values compare the image-guided VISUMAX 800 with the VISUMAX 500. (B-D) Distribution of residual astigmatism in all eyes (B), in eyes with preoperative astigmatism of 1.00 to <2.00 D (C), and in eyes with preoperative astigmatism of 2.00 D or more (D). The dashed line marks 0.50 D; n gives the number of eyes in the image-guided VISUMAX 800, VISUMAX 500, and manually marked VISUMAX 800 groups. Astigmatism is the magnitude of the manifest refractive cylinder.

**Table 2.** Refractive and Visual Outcomes.

| **Outcome** | **Image-Guided VISUMAX 800** | **Uncompensated VISUMAX 500** | **Manually Marked VISUMAX 800** | **P Value, Image-Guided vs VISUMAX 500** | **P Value, Image-Guided vs Manually Marked** | **Weighted Difference, Image-Guided vs VISUMAX 500 (95% CI)** |
|---|---|---|---|---|---|---|
| Residual astigmatism at 3 months |  |  |  |  |  |  |
| Mean ± SD, D | 0.29 ± 0.26 | 0.30 ± 0.34 | 0.37 ± 0.31 | .64 | .009 | — |
| ≤0.50 D, all eyes, No./total (%) | 147/161 (91.3%) | 205/244 (84.0%) | 225/277 (81.2%) | .041 | .004 | 5.6 (−2.1 to 12.6) |
| ≤0.50 D, preoperative astigmatism 1.00 to <2.00 D | 112/122 (91.8%) | 143/157 (91.1%) | 146/170 (85.9%) | .83 | .10 | −0.6 (−7.8 to 7.3) |
| ≤0.50 D, preoperative astigmatism ≥2.00 D | 35/39 (89.7%) | 62/87 (71.3%) | 79/107 (73.8%) | .025 | .036 | 19.7 (5.1 to 34.5) |
| >0.75 D, all eyes | 2/161 (1.2%) | 14/244 (5.7%) | 22/277 (7.9%) | .028 | .002 | −4.7 (−8.7 to −0.2) |
| UDVA 20/16 or better |  |  |  |  |  |  |
| Day 1 | 28/161 (17.4%) | 2/244 (0.8%) | 43/277 (15.5%) | <.001 | .66 | 17.3 (11.1 to 24.7) |
| Week 1 | 66/161 (41.0%) | 28/244 (11.5%) | 102/277 (36.8%) | <.001 | .48 | 30.8 (21.3 to 40.6) |
| Month 1 | 99/161 (61.5%) | 78/244 (32.0%) | 145/277 (52.3%) | <.001 | .12 | 30.4 (18.4 to 41.2) |
| Month 3 | 105/161 (65.2%) | 115/244 (47.1%) | 180/277 (65.0%) | .002 | .97 | 22.6 (11.1 to 33.8) |
| UDVA 20/20 or better at 3 months | 156/161 (96.9%) | 232/244 (95.1%) | 270/277 (97.5%) | .36 | .75 | 1.1 (−3.7 to 5.1) |
| Spherical equivalent at 3 months |  |  |  |  |  |  |
| Within ±0.50 D of target | 136/161 (84.5%) | 219/244 (89.8%) | 249/277 (89.9%) | .13 | .13 | −5.2 (−12.7 to 2.8) |
| Within ±1.00 D of target | 161/161 (100.0%) | 240/244 (98.4%) | 273/277 (98.6%) | .28 | .47 | 2.4 (0.0 to 5.4) |
| Change in spherical equivalent >0.50 D between 1 and 3 months | 0/161 (0.0%) | 23/244 (9.4%) | 11/277 (4.0%) | <.001 | .045 | −7.4 (−11.1 to −4.4) |
| Safety and efficacy at 3 months |  |  |  |  |  |  |
| Loss of 1 line of CDVA | 1/161 (0.6%) | 2/244 (0.8%) | 2/277 (0.7%) | .81 | .90 | — |
| Loss of ≥2 lines of CDVA | 0/161 (0.0%) | 0/244 (0.0%) | 0/277 (0.0%) | >.99 | >.99 | — |
| Safety index | 1.17 ± 0.14 | 1.09 ± 0.15 | 1.14 ± 0.12 | <.001 | .13 | 0.07 (0.03 to 0.11) |
| Efficacy index | 1.13 ± 0.14 | 1.06 ± 0.15 | 1.11 ± 0.14 | <.001 | .066 | 0.07 (0.03 to 0.10) |

Values are No./total (%) of eyes or mean ± SD. UDVA 20/16 corresponds to a decimal acuity of 1.2. The target spherical equivalent was +0.25 D in patients younger than 30 years and plano in older patients. P values compare the observed outcomes and are from generalized estimating equations that accounted for the correlation between the 2 eyes of a patient, or from a patient-level permutation test when a group had no events or no nonevents. Weighted differences are overlap-weighted differences between the image-guided VISUMAX 800 and VISUMAX 500 groups, in percentage points for proportions, with 95% CIs from patient-level bootstrap resampling; dashes indicate outcomes for which a weighted difference was not estimated.
CDVA = corrected distance visual acuity; UDVA = uncorrected distance visual acuity.

### Angle of Error and Cyclotorsion

The correction index did not differ between the image-guided and VISUMAX 500 groups (0.99 ± 0.21 vs 1.00 ± 0.18; *P* = .63), nor in either astigmatism subgroup (Table 3). In eyes with preoperative astigmatism ≥2.00 D, the absolute angle of error was 1.9° ± 2.5° with image guidance and 3.3° ± 4.1° with VISUMAX 500 (*P* = .023), and 92.3% (36/39) versus 73.6% (64/87) had an absolute angle of error ≤5° (*P* = .004; Figure 2). OcuLign Auto detected cyclotorsion in 91.9% (148/161) of eyes, with a mean absolute rotation of 3.1° ± 2.3° (range, 0° –11°). Mean rotation was 3.2° in eyes with 1.00 to <2.00 D of preoperative astigmatism and 2.9° in those with ≥2.00 D (Supplemental Table 1). Without compensation, these rotations would have produced mean residual astigmatism of 0.14 D and 0.25 D in the respective subgroups, with a maximum of 0.9 D.

**FIGURE 2.**
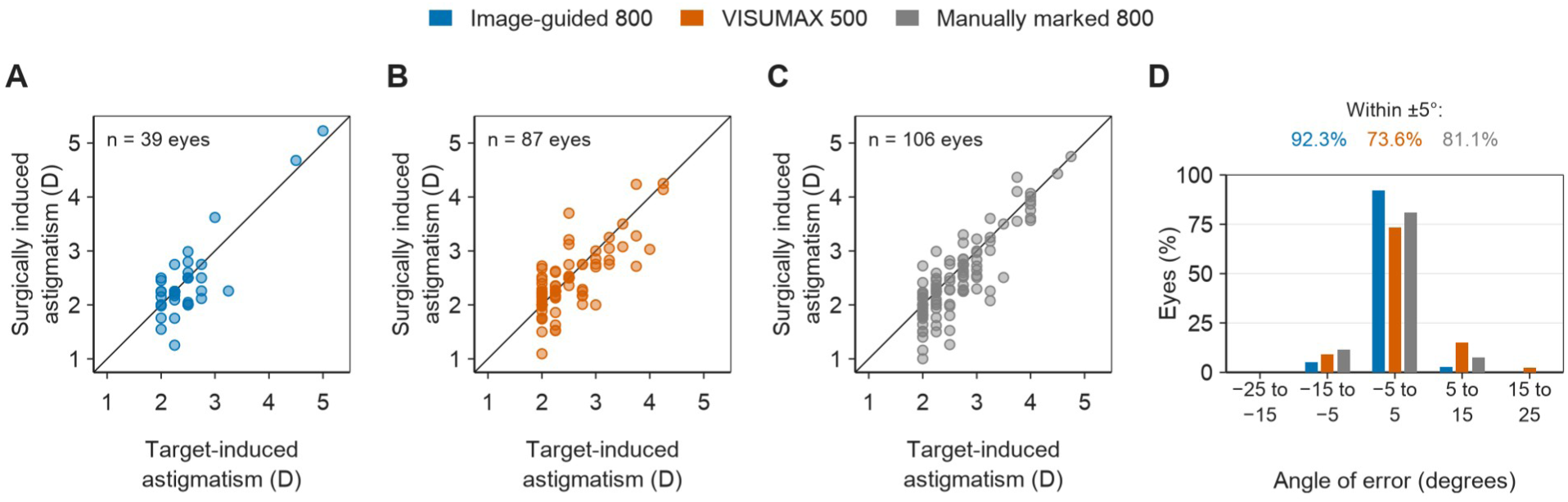
Vector analysis of the astigmatic correction at 3 months in eyes with preoperative astigmatism of 2.00 D or more. (A-C) Surgically induced astigmatism plotted against target-induced astigmatism in the image-guided VISUMAX 800 (A), uncompensated VISUMAX 500 (B), and manually marked VISUMAX 800 (C) groups. Each point represents 1 eye; the line indicates equal surgically induced and target-induced astigmatism. (D) Distribution of the angle of error. The percentages above the panel indicate the proportion of eyes with an angle of error within ±5° (*P* = .004 for image-guided VISUMAX 800 vs VISUMAX 500; *P* = .045 vs manually marked VISUMAX 800). Vector analysis included 106 of the 107 manually marked eyes.

**Table 3.** Vector Analysis of the Astigmatic Correction at 3 Months.

| **Index** | **Image-Guided VISUMAX 800** | **Uncompensated VISUMAX 500** | **Manually Marked VISUMAX 800** | **P Value, Image-Guided vs VISUMAX 500** | **P Value, Image-Guided vs Manually Marked** |
|---|---|---|---|---|---|
| All eyes |  |  |  |  |  |
| Target-induced astigmatism, D | 1.57 ± 0.64 | 1.83 ± 0.61 | 1.86 ± 0.76 | .001 | <.001 |
| Surgically induced astigmatism, D | 1.55 ± 0.69 | 1.81 ± 0.62 | 1.78 ± 0.78 | .002 | .010 |
| Difference vector, D | 0.29 ± 0.26 | 0.30 ± 0.34 | 0.37 ± 0.31 | .64 | .010 |
| Correction index | 0.99 ± 0.21 | 1.00 ± 0.18 | 0.96 ± 0.21 | .63 | .27 |
| Magnitude of error, D | −0.02 ± 0.30 | −0.02 ± 0.32 | −0.08 ± 0.34 | .85 | .11 |
| Angle of error, ° | 0.6 ± 5.9 | 0.1 ± 4.9 | −0.6 ± 6.7 | .36 | .053 |
| Absolute angle of error, ° | 3.5 ± 4.8 | 3.0 ± 3.9 | 4.1 ± 5.3 | .29 | .22 |
| Absolute angle of error ≤5°, No./total (%) | 121/161 (75.2%) | 182/244 (74.6%) | 192/276 (69.6%) | .90 | .22 |
| Index of success | 0.20 ± 0.20 | 0.17 ± 0.18 | 0.21 ± 0.20 | .079 | .62 |
| Preoperative astigmatism 1.00 to <2.00 D |  |  |  |  |  |
| Target-induced astigmatism, D | 1.28 ± 0.28 | 1.48 ± 0.23 | 1.38 ± 0.27 | <.001 | .005 |
| Surgically induced astigmatism, D | 1.27 ± 0.39 | 1.48 ± 0.34 | 1.34 ± 0.39 | <.001 | .17 |
| Difference vector, D | 0.27 ± 0.25 | 0.24 ± 0.27 | 0.32 ± 0.30 | .38 | .14 |
| Correction index | 0.99 ± 0.23 | 1.01 ± 0.19 | 0.98 ± 0.24 | .64 | .56 |
| Magnitude of error, D | −0.01 ± 0.27 | 0.01 ± 0.27 | −0.04 ± 0.31 | .70 | .44 |
| Angle of error, ° | 1.0 ± 6.5 | −0.5 ± 4.8 | −0.8 ± 7.8 | .042 | .034 |
| Absolute angle of error, ° | 4.0 ± 5.2 | 2.9 ± 3.8 | 4.8 ± 6.2 | .037 | .27 |
| Absolute angle of error ≤5°, No./total (%) | 85/122 (69.7%) | 118/157 (75.2%) | 106/170 (62.4%) | .32 | .21 |
| Index of success | 0.22 ± 0.22 | 0.17 ± 0.19 | 0.24 ± 0.23 | .024 | .55 |
| Preoperative astigmatism ≥2.00 D |  |  |  |  |  |
| Target-induced astigmatism, D | 2.48 ± 0.62 | 2.45 ± 0.58 | 2.64 ± 0.65 | .86 | .29 |
| Surgically induced astigmatism, D | 2.41 ± 0.73 | 2.40 ± 0.58 | 2.48 ± 0.74 | .94 | .66 |
| Difference vector, D | 0.35 ± 0.29 | 0.42 ± 0.41 | 0.44 ± 0.32 | .31 | .085 |
| Correction index | 0.97 ± 0.16 | 0.99 ± 0.16 | 0.94 ± 0.15 | .66 | .29 |
| Magnitude of error, D | −0.07 ± 0.38 | −0.06 ± 0.40 | −0.15 ± 0.38 | .85 | .27 |
| Angle of error, ° | −0.7 ± 3.1 | 1.1 ± 5.1 | −0.3 ± 4.2 | .009 | .60 |
| Absolute angle of error, ° | 1.9 ± 2.5 | 3.3 ± 4.1 | 3.1 ± 2.9 | .023 | .017 |
| Absolute angle of error ≤5°, No./total (%) | 36/39 (92.3%) | 64/87 (73.6%) | 86/106 (81.1%) | .004 | .045 |
| Index of success | 0.14 ± 0.12 | 0.17 ± 0.16 | 0.17 ± 0.13 | .31 | .17 |

Values are mean ± SD or No./total (%) of eyes. Vector analysis followed the Alpins method. The manually marked VISUMAX 800 group included 276 eyes in the vector analysis (106 with preoperative astigmatism ≥2.00 D). In eyes with preoperative astigmatism ≥2.00 D, the overlap-weighted difference in the proportion of eyes with an absolute angle of error ≤5° between the image-guided VISUMAX 800 and VISUMAX 500 groups was 23.1 percentage points (95% CI, 10.0 to 38.3). P values are from generalized estimating equations that accounted for the correlation between the 2 eyes of a patient.

### Manual Marking on the Same Platform

Among manually marked eyes treated with VISUMAX 800, 81.2% (225/277) achieved residual astigmatism ≤0.50 D at 3 months. This proportion did not differ from that with VISUMAX 500 (*P* = .46) and was lower than that with image guidance (*P* = .004). In eyes with preoperative astigmatism ≥2.00 D, the proportion was 73.8% (79/107; *P* = .73 vs VISUMAX 500 and *P* = .036 vs image guidance; three-group overlap-weighted difference vs image guidance, +16.0 percentage points [95% CI, 0.3 to 29.1]; Supplemental Table 2), and the absolute angle of error was 3.1° ± 2.9° (*P* = .71 vs VISUMAX 500 and *P* = .017 vs image guidance; Supplemental Table 3). The surgeon applied a rotation based on corneal marks in 54.5% (151/277) of eyes. Mean absolute applied rotation was 1.3° ± 1.8°, less than the rotation detected by automatic registration (*P* < .001).

### Visual Recovery

UDVA was better in the image-guided group than in the VISUMAX 500 group at every visit (Table 2). UDVA of 20/16 or better (decimal acuity ≥1.2) was achieved in 17.4% versus 0.8% at 1 day, 41.0% versus 11.5% at 1 week, 61.5% versus 32.0% at 1 month, and 65.2% versus 47.1% at 3 months (all *P* ≤ .002; Figure 3A). The corresponding proportions in the manual-marking group were 15.5%, 36.8%, 52.3%, and 65.0%, all higher than those with VISUMAX 500 (all *P* < .001) and not different from those with image guidance. Among eyes with 1.00 to <2.00 D of preoperative astigmatism, UDVA of 20/16 or better was achieved in 64.8% versus 35.0% at 1 month (*P* < .001) and 68.0% versus 47.8% at 3 months (*P* = .002). Among eyes with ≥2.00 D, the proportions were 51.3% versus 26.4% at 1 month (*P* = .009) and 56.4% versus 46.0% at 3 months (*P* = .28; Supplemental Table 2). At 3 months, UDVA of 20/20 or better was achieved in 96.9%, 95.1%, and 97.5% of eyes in the image-guided, VISUMAX 500, and manual-marking groups, respectively (Table 2).

**FIGURE 3.**
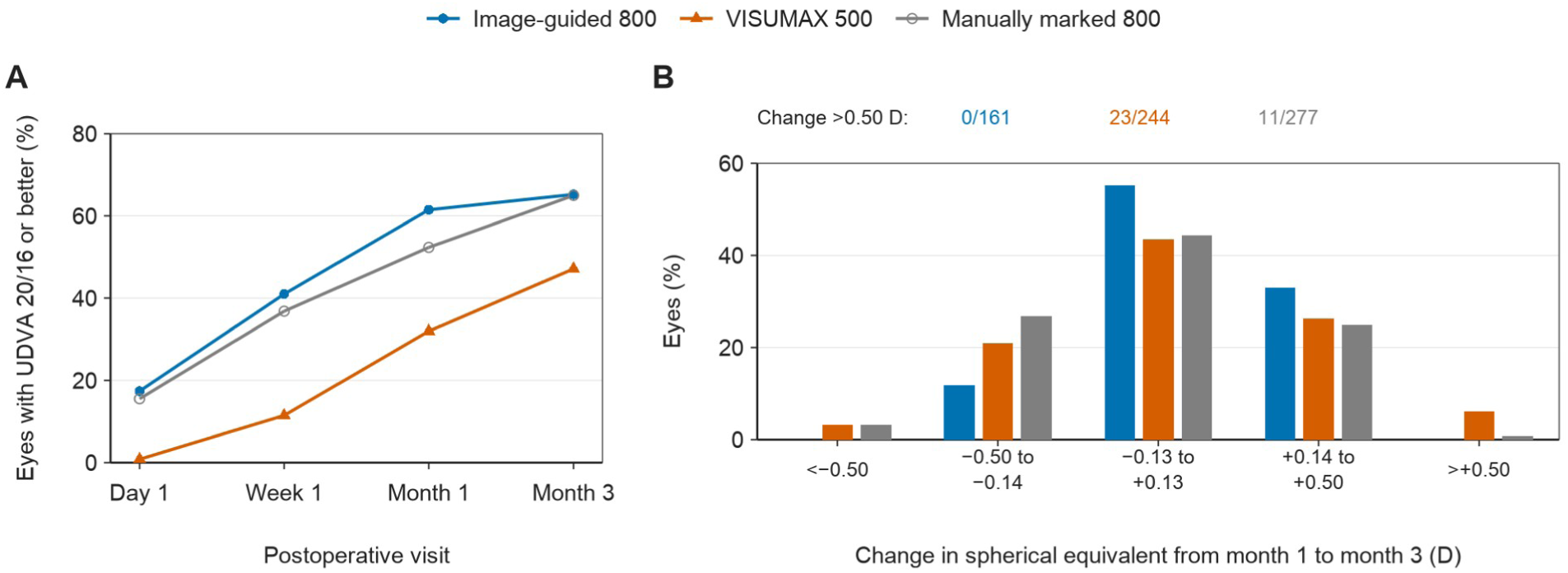
Visual recovery and refractive stability after keratorefractive lenticule extraction with the image-guided VISUMAX 800, the uncompensated VISUMAX 500, and the manually marked VISUMAX 800. (A) Percentage of eyes with uncorrected distance visual acuity of 20/16 or better at each postoperative visit (*P* ≤ .002 for image-guided VISUMAX 800 vs VISUMAX 500 at every visit). (B) Distribution of the change in spherical equivalent from 1 month to 3 months (3-month value minus 1-month value; negative values indicate a myopic change). The numbers above the panel indicate the number of eyes in which spherical equivalent changed by more than 0.50 D (*P* < .001 for image-guided VISUMAX 800 vs VISUMAX 500; *P* = .045 vs manually marked VISUMAX 800).

### Refractive Stability and Spherical Equivalent

Spherical equivalent changed by >0.50 D between 1 and 3 months in no image-guided eyes (0/161), compared with 9.4% of VISUMAX 500 eyes (23/244; *P* < .001) and 4.0% of manually marked eyes (11/277; *P* = .045). The manual-marking group also had fewer such changes than the VISUMAX 500 group (*P* = .022; Figure 3B). The proportions in the image-guided and VISUMAX 500 groups were 0% versus 8.3% among eyes with 1.00 to <2.00 D of preoperative astigmatism (*P* < .001) and 0% versus 11.5% among those with ≥2.00 D (*P* = .031). At 3 months, spherical equivalent was within ±0.50 D of target in 84.5% (136/161) of image-guided eyes and 89.8% (219/244) of VISUMAX 500 eyes (*P* = .13); 100% and 98.4%, respectively, were within ±1.00 D (Table 2).

### Safety

No eye in any group lost 2 or more lines of CDVA. One eye in the image-guided group, 2 in the VISUMAX 500 group, and 2 in the manual-marking group lost 1 line. At 3 months, the safety indices were 1.17, 1.09, and 1.14, and the efficacy indices were 1.13, 1.06, and 1.11, respectively. No suction loss or cap tear occurred in the image-guided or VISUMAX 500 groups.

## Discussion

Automatic iris registration improved the accuracy of astigmatic correction with KLEx in eyes with preoperative astigmatism ≥1.00 D, reducing residual astigmatism >0.75 D overall and yielding substantial gains in eyes with preoperative astigmatism ≥2.00 D after baseline standardization. Image-guided VISUMAX 800 provided better UDVA than uncompensated VISUMAX 500 from the first postoperative day, and refraction remained unchanged between 1 and 3 months. To our knowledge, this is the first study to compare VISUMAX 800 with automatic iris registration and uncompensated VISUMAX 500 across an astigmatic range beginning at 1.00 D, and the first to include manually marked eyes treated on the same platform as a reference.

The correction index was close to 1 in both groups, indicating similar accuracy in the magnitude of astigmatic correction; the groups differed in the alignment of the treatment axis with the astigmatic axis. OcuLign Auto detected cyclotorsion in 92% of eyes, averaging 3.1°. The magnitude was similar in eyes with preoperative astigmatism of 1.00 to <2.00 D and ≥2.00 D (3.2° and 2.9°, respectively), indicating that cyclotorsion was unrelated to astigmatism magnitude. For a given rotation, the residual astigmatism is proportional to the magnitude of astigmatism being corrected.^7^ Without compensation, mean residual astigmatism attributable to these rotations would have been 0.14 D and 0.25 D in the 2 subgroups. Automatic registration therefore eliminates more residual astigmatism as preoperative astigmatism increases: across all eyes, residual astigmatism >0.75 D decreased by 4.7 percentage points after baseline weighting, and in eyes with preoperative astigmatism ≥2.00 D, residual astigmatism ≤0.50 D increased by 18.5 percentage points observed (19.7 percentage points after overlap weighting). In excimer laser surgery, iris registration has also shown a significant benefit in eyes with 2.00 to <3.00 D of preoperative astigmatism.^23^

Manual marking on the same VISUMAX 800 platform resulted in residual astigmatism ≤0.50 D in 81.2% of eyes, comparable to 84.0% with VISUMAX 500 and lower than 91.3% with image guidance (*P* = .004). The improvement in astigmatic correction was therefore attributable to automatic iris registration itself. Using corneal marks, the surgeon applied a rotation in only approximately half of eyes, averaging 1.3°. Previous studies have also reported inconsistent effects of manual marking.^9–11^ Manual marking cannot replace automatic registration.

Two meta-analyses reported similar proportions of eyes with residual astigmatism ≤0.50 D after treatment with the 2 platforms.^15,16^ None of the included studies reported using automatic iris registration. Manually marked VISUMAX 800 eyes in our study likewise did not differ from VISUMAX 500 eyes. Kim and Chung found better astigmatic correction with automatic registration in eyes with 3.00 to 5.00 D of preoperative astigmatism^20^; our study found the same benefit across the range beginning at 1.00 D. Whether the 2 platforms provide comparable astigmatic correction depends on how cyclotorsion is compensated, rather than on the platform model. Future comparative studies and meta-analyses should report the method of cyclotorsion compensation in each group and pool results separately by compensation method.

On the first postoperative day, UDVA of 20/16 or better was achieved in 17.4% of image-guided eyes, 15.5% of manually marked VISUMAX 800 eyes, and 0.8% of VISUMAX 500 eyes. Faster visual recovery therefore arose from the platform itself. VISUMAX 800 has shorter suction and lenticule scanning times^24^ and produces a more regular lenticule surface.^12^ Earlier comparisons with 30 to 100 eyes per group did not show this advantage.^18,24,25^ Our 2 independent VISUMAX 800 cohorts, comprising 438 eyes, gave consistent results. Spherical equivalent changed by >0.50 D between 1 and 3 months in 9.4% of VISUMAX 500 eyes, 4.0% of manually marked eyes, and no image-guided eyes; 1-month refraction in the image-guided group remained unchanged through 3 months. These gains in visual recovery and 1-to-3-month refractive stability were independent of astigmatic correction and occurred across the range of preoperative astigmatism.

With uncompensated VISUMAX 500, the proportion of eyes achieving residual astigmatism ≤0.50 D decreased from 91.1% in eyes with 1.00 to <2.00 D of preoperative astigmatism to 71.3% in those with ≥2.00 D. With image guidance, the corresponding proportions were 91.8% and 89.7%. Automatic iris registration thus maintained the accuracy of KLEx throughout the astigmatic range beginning at 1.00 D. A contralateral-eye comparison using OcuLign iris registration also found similar correction indices and angles of error in eyes with high and moderate-to-low astigmatism.^26^ Cyclotorsion cannot be predicted preoperatively; a 10° rotation in an eye with 1.50 D of astigmatism leaves approximately 0.5 D of residual astigmatism. Automatic iris registration should therefore be used in every eye with preoperative astigmatism ≥1.00 D.

As in previous comparisons of the 2 platforms,^17,27^ this was a retrospective study, and the 3 groups were enrolled sequentially as our center upgraded its equipment. The same surgical team treated all groups using the same refraction protocol, nomogram, and postoperative regimen, and the primary comparisons were standardized for baseline characteristics. Follow-up extended to 3 months. Although 1-month refraction in the image-guided group remained unchanged through 3 months, longer follow-up can confirm the long-term maintenance of this result. Whether more accurate axis alignment also improves aberrations and contrast sensitivity can be addressed by including visual quality measures in subsequent studies. The increasing benefit with preoperative astigmatism follows from the geometry of rotational error and should also apply to other KLEx platforms with cyclotorsion compensation, which can be evaluated in multicenter studies.

Excimer laser platforms have long incorporated routine cyclotorsion compensation, whereas astigmatic correction with first-generation KLEx lagged behind LASIK.^1^ Automatic iris registration provides the cyclotorsion compensation that KLEx lacked, allowing high astigmatism to be corrected as accurately as low astigmatism. With cyclotorsion compensation, residual astigmatism after KLEx has been lower than after femtosecond laser-assisted LASIK.^28^ Astigmatic correction is no longer a disadvantage of KLEx. Conclusions that the 2 platforms provide comparable astigmatic correction do not apply to VISUMAX 800 with automatic iris registration. Evaluation and comparison of astigmatic correction across KLEx platforms should be based on the method of cyclotorsion compensation. Image-guided VISUMAX 800 should be preferred for KLEx in eyes with preoperative astigmatism ≥1.00 D; manual marking cannot replace automatic registration. Patients gain more accurate astigmatic correction, better UDVA from the first postoperative day, and unchanged refraction from 1 to 3 months.

## Data Availability

De-identified data and analysis code are available from the corresponding author upon reasonable request.

## Declarations

### Ethics Approval and Consent

The study adhered to the Declaration of Helsinki and was approved by the institutional ethics committee. Informed consent was obtained from all patients.

### Declaration of Generative AI and AI-Assisted Technologies

During the preparation of this work, the authors used Claude (Anthropic) and GPT (OpenAI) to improve readability and language and to assist with writing analysis code. After using these tools, the authors reviewed and edited the content as needed and take full responsibility for the content of the publication.

