## Supplementary Information: Supplemental Tables 1-3 and Supplemental Figures 1-4 for "Astigmatic Correction and Visual Recovery After Keratorefractive Lenticule Extraction With Image-Guided VISUMAX 800 or Uncompensated VISUMAX 500"

Contents: Supplemental Tables 1–3 and Supplemental Figures 1–4.

### Supplemental Table 1. Cyclotorsion Compensation Applied in the Two VISUMAX 800 Groups

| Variable | Image-Guided VISUMAX 800 | Manually Marked VISUMAX 800 |
| --- | ---: | ---: |
| All eyes | | |
| Eyes, No. | 161 | 277 |
| Rotation, mean ± SD, ° | 3.1 ± 2.3 | 1.3 ± 1.8 |
| Median (IQR), ° | 3.0 (1.0 to 4.0) | 1.0 (0.0 to 2.0) |
| Range, ° | 0.0 to 11.0 | 0.0 to 13.0 |
| 0°, No. (%) | 13/161 (8.1%) | 126/277 (45.5%) |
| 1° to 2° | 61/161 (37.9%) | 103/277 (37.2%) |
| 3° to 5° | 64/161 (39.8%) | 42/277 (15.2%) |
| 6° to 9° | 21/161 (13.0%) | 4/277 (1.4%) |
| ≥10° | 2/161 (1.2%) | 2/277 (0.7%) |
| Residual astigmatism expected without compensation, mean (maximum), D | 0.17 (0.90) | — |
| 1.00 to <2.00 D | | |
| Eyes, No. | 122 | 170 |
| Rotation, mean ± SD, ° | 3.2 ± 2.3 | 1.4 ± 1.8 |
| Median (IQR), ° | 3.0 (1.0 to 4.0) | 1.0 (0.0 to 2.0) |
| Range, ° | 0.0 to 11.0 | 0.0 to 13.0 |
| 0°, No. (%) | 10/122 (8.2%) | 64/170 (37.6%) |
| 1° to 2° | 45/122 (36.9%) | 77/170 (45.3%) |
| 3° to 5° | 50/122 (41.0%) | 26/170 (15.3%) |
| 6° to 9° | 15/122 (12.3%) | 2/170 (1.2%) |
| ≥10° | 2/122 (1.6%) | 1/170 (0.6%) |
| Residual astigmatism expected without compensation, mean (maximum), D | 0.14 (0.59) | — |
| ≥2.00 D | | |
| Eyes, No. | 39 | 107 |
| Rotation, mean ± SD, ° | 2.9 ± 2.3 | 1.2 ± 1.9 |
| Median (IQR), ° | 3.0 (1.0 to 4.0) | 0.0 (0.0 to 2.0) |
| Range, ° | 0.0 to 9.0 | 0.0 to 10.0 |
| 0°, No. (%) | 3/39 (7.7%) | 62/107 (57.9%) |
| 1° to 2° | 16/39 (41.0%) | 26/107 (24.3%) |
| 3° to 5° | 14/39 (35.9%) | 16/107 (15.0%) |
| 6° to 9° | 6/39 (15.4%) | 2/107 (1.9%) |
| ≥10° | 0/39 (0.0%) | 1/107 (0.9%) |
| Residual astigmatism expected without compensation, mean (maximum), D | 0.25 (0.90) | — |

Rotation is the absolute cyclotorsion compensation applied to the treatment pattern. In the image-guided group the rotation was registered automatically from the preoperative iris reference image; in the manually marked group it was set by the surgeon from corneal marks. The residual astigmatism expected without compensation was calculated as $2 \times \text{programmed astigmatism} \times \sin(\text{rotation})$. The mean rotation and the proportion of eyes with no rotation differed between the groups (both $P < .001$, all eyes).

### Supplemental Table 2. Refractive and Visual Outcomes in All Eyes and by Preoperative Astigmatism

| Outcome | Image-Guided VISUMAX 800 | Uncompensated VISUMAX 500 | Manually Marked VISUMAX 800 | P Value, Image-Guided vs VISUMAX 500 | P Value, Image-Guided vs Manually Marked | P Value, Manually Marked vs VISUMAX 500 |
| --- | ---: | ---: | ---: | ---: | ---: | ---: |
| All eyes | | | | | | |
| Residual astigmatism, mean ± SD, D | 0.29 ± 0.26 | 0.30 ± 0.34 | 0.37 ± 0.31 | .64 | .009 | .053 |
| Residual astigmatism ≤0.50 D | 147/161 (91.3%) | 205/244 (84.0%) | 225/277 (81.2%) | .041 | .004 | .46 |
| Residual astigmatism >0.75 D | 2/161 (1.2%) | 14/244 (5.7%) | 22/277 (7.9%) | .028 | .002 | .41 |
| UDVA 20/16 or better, day 1 | 28/161 (17.4%) | 2/244 (0.8%) | 43/277 (15.5%) | <.001 | .66 | <.001 |
| UDVA 20/16 or better, week 1 | 66/161 (41.0%) | 28/244 (11.5%) | 102/277 (36.8%) | <.001 | .48 | <.001 |
| UDVA 20/16 or better, month 1 | 99/161 (61.5%) | 78/244 (32.0%) | 145/277 (52.3%) | <.001 | .12 | <.001 |
| UDVA 20/16 or better, month 3 | 105/161 (65.2%) | 115/244 (47.1%) | 180/277 (65.0%) | .002 | .97 | <.001 |
| UDVA 20/20 or better, month 3 | 156/161 (96.9%) | 232/244 (95.1%) | 270/277 (97.5%) | .36 | .75 | .21 |
| Spherical equivalent within ±0.50 D of target | 136/161 (84.5%) | 219/244 (89.8%) | 249/277 (89.9%) | .13 | .13 | .96 |
| Spherical equivalent within ±1.00 D of target | 161/161 (100.0%) | 240/244 (98.4%) | 273/277 (98.6%) | .28 | .47 | .88 |
| Change in spherical equivalent >0.50 D between 1 and 3 months | 0/161 (0.0%) | 23/244 (9.4%) | 11/277 (4.0%) | <.001 | .045 | .022 |
| Loss of 1 line of CDVA | 1/161 (0.6%) | 2/244 (0.8%) | 2/277 (0.7%) | .81 | .90 | .90 |
| Loss of ≥2 lines of CDVA | 0/161 (0.0%) | 0/244 (0.0%) | 0/277 (0.0%) | >.99 | >.99 | >.99 |
| Safety index | 1.17 ± 0.14 | 1.09 ± 0.15 | 1.14 ± 0.12 | <.001 | .13 | <.001 |
| Efficacy index | 1.13 ± 0.14 | 1.06 ± 0.15 | 1.11 ± 0.14 | <.001 | .066 | .005 |
| Preoperative astigmatism 1.00 to <2.00 D | | | | | | |
| Residual astigmatism, mean ± SD, D | 0.27 ± 0.25 | 0.24 ± 0.27 | 0.32 ± 0.30 | .38 | .14 | .015 |
| Residual astigmatism ≤0.50 D | 112/122 (91.8%) | 143/157 (91.1%) | 146/170 (85.9%) | .83 | .10 | .14 |
| Residual astigmatism >0.75 D | 0/122 (0.0%) | 3/157 (1.9%) | 9/170 (5.3%) | .25 | .017 | .12 |
| UDVA 20/16 or better, day 1 | 22/122 (18.0%) | 0/157 (0.0%) | 34/170 (20.0%) | <.001 | .71 | <.001 |
| UDVA 20/16 or better, week 1 | 55/122 (45.1%) | 16/157 (10.2%) | 76/170 (44.7%) | <.001 | .96 | <.001 |
| UDVA 20/16 or better, month 1 | 79/122 (64.8%) | 55/157 (35.0%) | 108/170 (63.5%) | <.001 | .85 | <.001 |
| UDVA 20/16 or better, month 3 | 83/122 (68.0%) | 75/157 (47.8%) | 130/170 (76.5%) | .002 | .15 | <.001 |
| UDVA 20/20 or better, month 3 | 118/122 (96.7%) | 151/157 (96.2%) | 170/170 (100.0%) | .81 | .075 | .015 |
| Spherical equivalent within ±0.50 D of target | 104/122 (85.2%) | 145/157 (92.4%) | 158/170 (92.9%) | .070 | .045 | .85 |
| Spherical equivalent within ±1.00 D of target | 122/122 (100.0%) | 156/157 (99.4%) | 168/170 (98.8%) | >.99 | >.99 | .68 |
| Change in spherical equivalent >0.50 D between 1 and 3 months | 0/122 (0.0%) | 13/157 (8.3%) | 6/170 (3.5%) | <.001 | .18 | .091 |
| Loss of 1 line of CDVA | 1/122 (0.8%) | 1/157 (0.6%) | 2/170 (1.2%) | .86 | .76 | .60 |
| Loss of ≥2 lines of CDVA | 0/122 (0.0%) | 0/157 (0.0%) | 0/170 (0.0%) | >.99 | >.99 | >.99 |
| Safety index | 1.17 ± 0.13 | 1.09 ± 0.15 | 1.15 ± 0.14 | <.001 | .34 | .005 |
| Efficacy index | 1.14 ± 0.14 | 1.07 ± 0.14 | 1.12 ± 0.14 | <.001 | .35 | .003 |

| Outcome | Image-Guided VISUMAX 800 | Uncompensated VISUMAX 500 | Manually Marked VISUMAX 800 | P Value, Image-Guided vs VISUMAX 500 | P Value, Image-Guided vs Manually Marked | P Value, Manually Marked vs VISUMAX 500 |
| --- | --- | --- | --- | --- | --- | --- |
| Preoperative astigmatism ≥2.00 D | | | | | | |
| Residual astigmatism, mean ± SD, D | 0.35 ± 0.29 | 0.42 ± 0.41 | 0.45 ± 0.32 | .31 | .075 | .64 |
| Residual astigmatism ≤0.50 D | 35/39 (89.7%) | 62/87 (71.3%) | 79/107 (73.8%) | .025 | .036 | .73 |
| Residual astigmatism >0.75 D | 2/39 (5.1%) | 11/87 (12.6%) | 13/107 (12.1%) | .19 | .17 | .93 |
| UDVA 20/16 or better, day 1 | 6/39 (15.4%) | 2/87 (2.3%) | 9/107 (8.4%) | .028 | .26 | .084 |
| UDVA 20/16 or better, week 1 | 11/39 (28.2%) | 12/87 (13.8%) | 26/107 (24.3%) | .096 | .66 | .081 |
| UDVA 20/16 or better, month 1 | 20/39 (51.3%) | 23/87 (26.4%) | 37/107 (34.6%) | .009 | .076 | .26 |
| UDVA 20/16 or better, month 3 | 22/39 (56.4%) | 40/87 (46.0%) | 50/107 (46.7%) | .28 | .31 | .93 |
| UDVA 20/20 or better, month 3 | 38/39 (97.4%) | 81/87 (93.1%) | 100/107 (93.5%) | .28 | .31 | .93 |
| Spherical equivalent within ±0.50 D of target | 32/39 (82.1%) | 74/87 (85.1%) | 91/107 (85.0%) | .70 | .69 | >.99 |
| Spherical equivalent within ±1.00 D of target | 39/39 (100.0%) | 84/87 (96.6%) | 105/107 (98.1%) | .83 | .58 | .58 |
| Change in spherical equivalent >0.50 D between 1 and 3 months | 0/39 (0.0%) | 10/87 (11.5%) | 5/107 (4.7%) | .031 | .45 | .10 |
| Loss of 1 line of CDVA | 0/39 (0.0%) | 1/87 (1.1%) | 0/107 (0.0%) | >.99 | >.99 | .33 |
| Loss of ≥2 lines of CDVA | 0/39 (0.0%) | 0/87 (0.0%) | 0/107 (0.0%) | >.99 | >.99 | >.99 |
| Safety index | 1.17 ± 0.16 | 1.09 ± 0.14 | 1.14 ± 0.10 | .009 | .23 | .023 |
| Efficacy index | 1.13 ± 0.13 | 1.06 ± 0.15 | 1.09 ± 0.12 | .010 | .077 | .24 |

Values are No./total (%) of eyes or mean ± SD. Outcomes other than visual acuity on day 1, week 1, and month 1 were assessed at 3 months. UDVA 20/16 corresponds to a decimal acuity of 1.2. The target spherical equivalent was +0.25 D in patients younger than 30 years and plano in older patients.

CDVA = corrected distance visual acuity; UDVA = uncorrected distance visual acuity.

### Supplemental Table 3. Vector Analysis in All Eyes and by Preoperative Astigmatism, With All Pairwise Comparisons

| Index | Image-Guided VISUMAX 800 | Uncompensated VISUMAX 500 | Manually Marked VISUMAX 800 | P Value, Image-Guided vs VISUMAX 500 | P Value, Image-Guided vs Manually Marked | P Value, Manually Marked vs VISUMAX 500 |
| --- | --- | --- | --- | --- | --- | --- |
| All eyes | | | | | | |
| Target-induced astigmatism, D | 1.57 ± 0.64 | 1.83 ± 0.61 | 1.86 ± 0.76 | .001 | <.001 | .62 |
| Surgically induced astigmatism, D | 1.55 ± 0.69 | 1.81 ± 0.62 | 1.78 ± 0.78 | .002 | .010 | .69 |
| Difference vector, D | 0.29 ± 0.26 | 0.30 ± 0.34 | 0.37 ± 0.31 | .64 | .010 | .058 |
| Correction index | 0.99 ± 0.21 | 1.00 ± 0.18 | 0.96 ± 0.21 | .63 | .27 | .060 |
| Magnitude of error, D | −0.02 ± 0.30 | −0.02 ± 0.32 | −0.08 ± 0.34 | .85 | .11 | .060 |
| Angle of error, ° | 0.6 ± 5.9 | 0.1 ± 4.9 | −0.6 ± 6.7 | .36 | .053 | .14 |
| Absolute angle of error, ° | 3.5 ± 4.8 | 3.0 ± 3.9 | 4.1 ± 5.3 | .29 | .22 | .009 |
| Absolute angle of error ≤5°, No./total (%) | 121/161 (75.2%) | 182/244 (74.6%) | 192/276 (69.6%) | .90 | .22 | .22 |
| Index of success | 0.20 ± 0.20 | 0.17 ± 0.18 | 0.21 ± 0.20 | .079 | .62 | .011 |
| Preoperative astigmatism 1.00 to <2.00 D | | | | | | |
| Target-induced astigmatism, D | 1.28 ± 0.28 | 1.48 ± 0.23 | 1.38 ± 0.27 | <.001 | .005 | <.001 |
| Surgically induced astigmatism, D | 1.27 ± 0.39 | 1.48 ± 0.34 | 1.34 ± 0.39 | <.001 | .17 | <.001 |
| Difference vector, D | 0.27 ± 0.25 | 0.24 ± 0.27 | 0.32 ± 0.30 | .38 | .14 | .015 |
| Correction index | 0.99 ± 0.23 | 1.01 ± 0.19 | 0.98 ± 0.24 | .64 | .56 | .23 |
| Magnitude of error, D | −0.01 ± 0.27 | 0.01 ± 0.27 | −0.04 ± 0.31 | .70 | .44 | .22 |
| Angle of error, ° | 1.0 ± 6.5 | −0.5 ± 4.8 | −0.8 ± 7.8 | .042 | .034 | .61 |
| Absolute angle of error, ° | 4.0 ± 5.2 | 2.9 ± 3.8 | 4.8 ± 6.2 | .037 | .27 | .001 |
| Absolute angle of error ≤5°, No./total (%) | 85/122 (69.7%) | 118/157 (75.2%) | 106/170 (62.4%) | .32 | .21 | .014 |
| Index of success | 0.22 ± 0.22 | 0.17 ± 0.19 | 0.24 ± 0.23 | .024 | .55 | .002 |
| Preoperative astigmatism ≥2.00 D | | | | | | |
| Target-induced astigmatism, D | 2.48 ± 0.62 | 2.45 ± 0.58 | 2.64 ± 0.65 | .86 | .29 | .084 |
| Surgically induced astigmatism, D | 2.41 ± 0.73 | 2.40 ± 0.58 | 2.48 ± 0.74 | .94 | .66 | .45 |
| Difference vector, D | 0.35 ± 0.29 | 0.42 ± 0.41 | 0.44 ± 0.32 | .31 | .085 | .67 |
| Correction index | 0.97 ± 0.16 | 0.99 ± 0.16 | 0.94 ± 0.15 | .66 | .29 | .088 |
| Magnitude of error, D | −0.07 ± 0.38 | −0.06 ± 0.40 | −0.15 ± 0.38 | .85 | .27 | .16 |
| Angle of error, ° | −0.7 ± 3.1 | 1.1 ± 5.1 | −0.3 ± 4.2 | .009 | .60 | .041 |
| Absolute angle of error, ° | 1.9 ± 2.5 | 3.3 ± 4.1 | 3.1 ± 2.9 | .023 | .017 | .71 |
| Absolute angle of error ≤5°, No./total (%) | 36/39 (92.3%) | 64/87 (73.6%) | 86/106 (81.1%) | .004 | .045 | .21 |
| Index of success | 0.14 ± 0.12 | 0.17 ± 0.16 | 0.17 ± 0.13 | .31 | .17 | .89 |

Values are mean ± SD or No./total (%) of eyes. Vector analysis followed the Alpins method. The manually marked VISUMAX 800 group included 276 eyes in the vector analysis (106 with preoperative astigmatism ≥2.00 D).

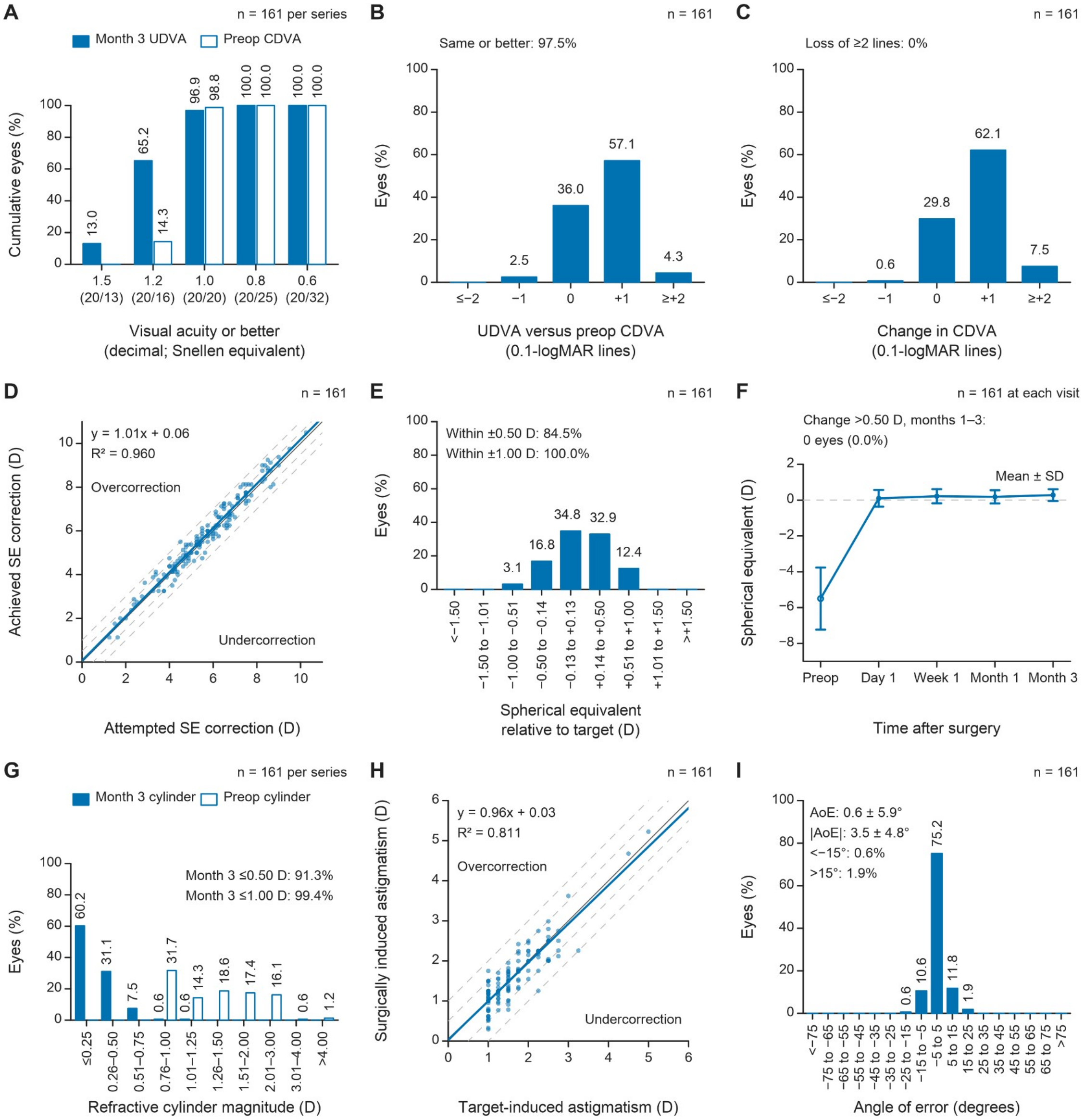


**SUPPLEMENTAL FIGURE 1.** Standard graphs for reporting refractive surgery outcomes 3 months after keratorefractive lenticule extraction with the image-guided VISUMAX 800 (161 eyes). (A) Cumulative uncorrected distance visual acuity (UDVA) at 3 months and preoperative corrected distance visual acuity (CDVA); acuity was recorded in decimal notation, and the Snellen equivalents are approximate. (B) Difference between UDVA at 3 months and preoperative CDVA, in lines (1 line = 0.1 logarithm of the minimum angle of resolution). (C) Change in CDVA from before surgery to 3 months, in lines. (D) Attempted versus achieved spherical equivalent (SE) correction. (E) Spherical equivalent at 3 months relative to the target (+0.25 D in patients younger than 30 years and plano in older patients). (F) Spherical equivalent at each visit (mean ± standard deviation [SD]), with the number of eyes in which it changed by more than 0.50 D between 1 and 3 months. (G) Refractive cylinder before surgery and at 3 months. (H) Surgically induced astigmatism plotted against target-induced astigmatism. (I) Angle of error (AoE), with the mean ± SD of its signed and absolute (|AoE|) values; angles of exactly −5° and 5° were assigned to the central bin. In D and H, each point represents 1 eye, the black line is the line of equality, the dashed lines mark ±0.50 D and ±1.00 D, and the colored line is the least-squares fit.

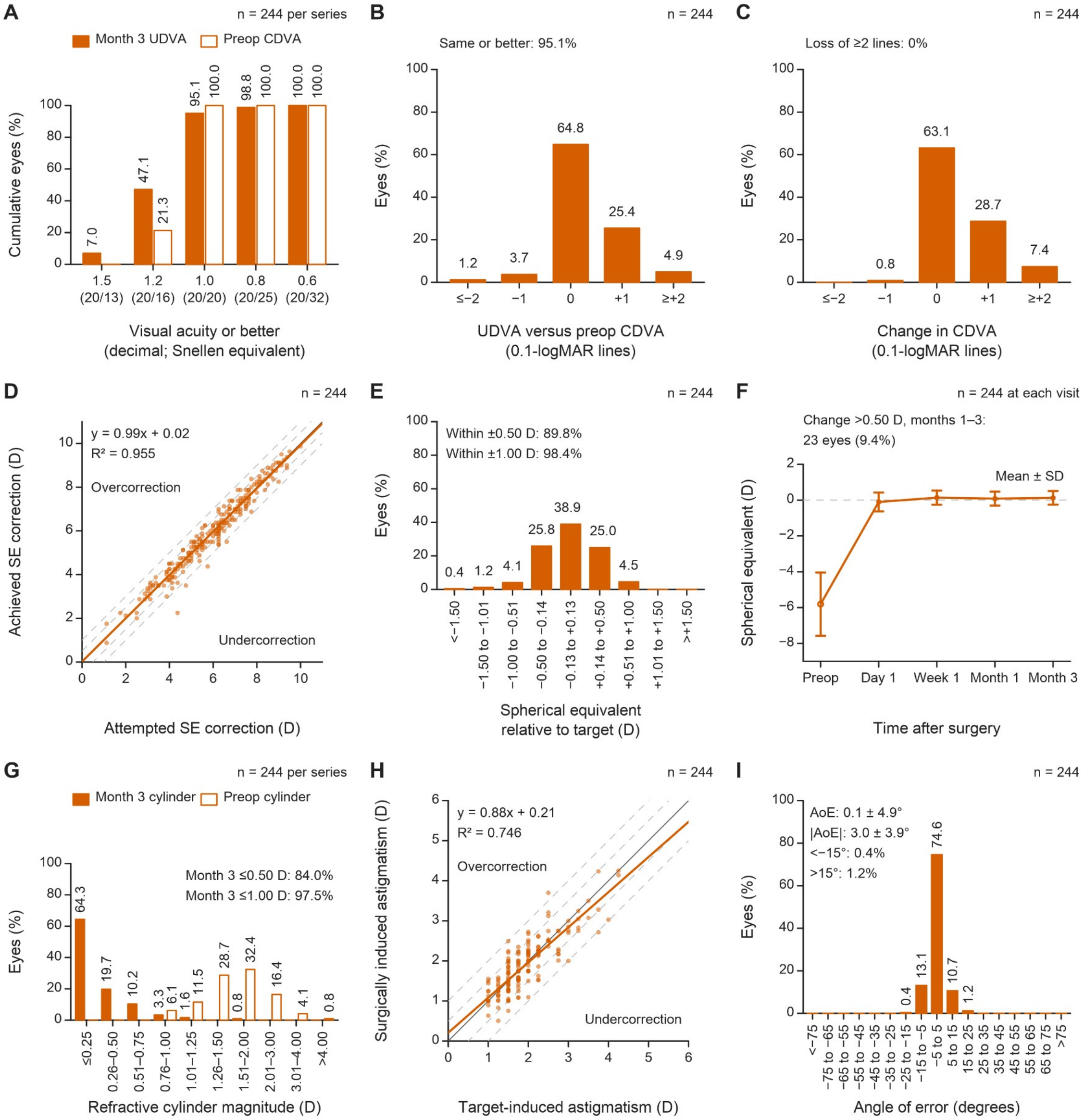


**SUPPLEMENTAL FIGURE 2.** Standard graphs for reporting refractive surgery outcomes 3 months after keratorefractive lenticule extraction with the uncompensated VISUMAX 500 (244 eyes). Panels are as in Supplemental Figure 1.

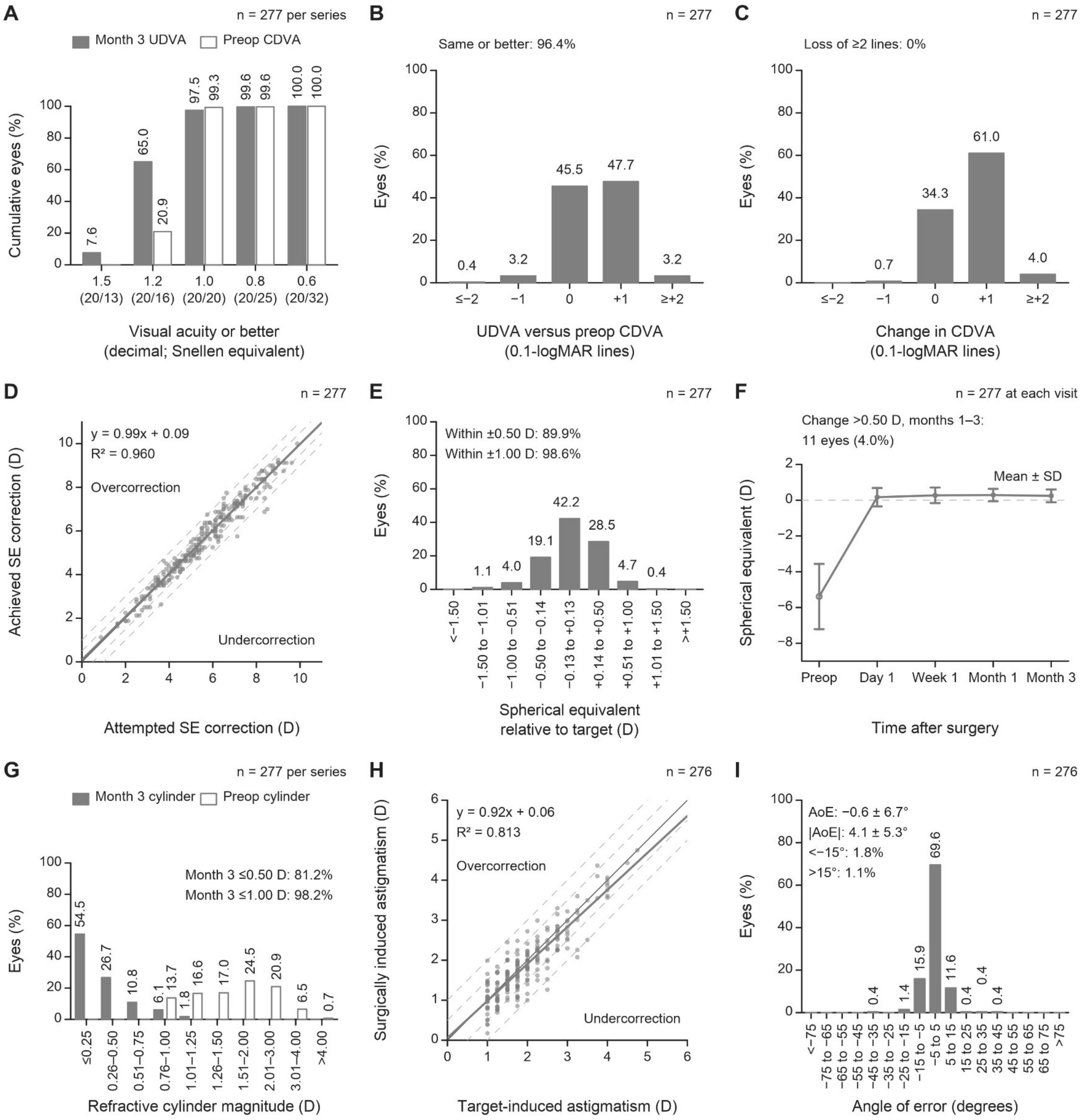


**SUPPLEMENTAL FIGURE 3.** Standard graphs for reporting refractive surgery outcomes 3 months after keratorefractive lenticule extraction with the manually marked VISUMAX 800 (277 eyes; the vector analysis in H and I included 276 eyes). Panels are as in Supplemental Figure 1.

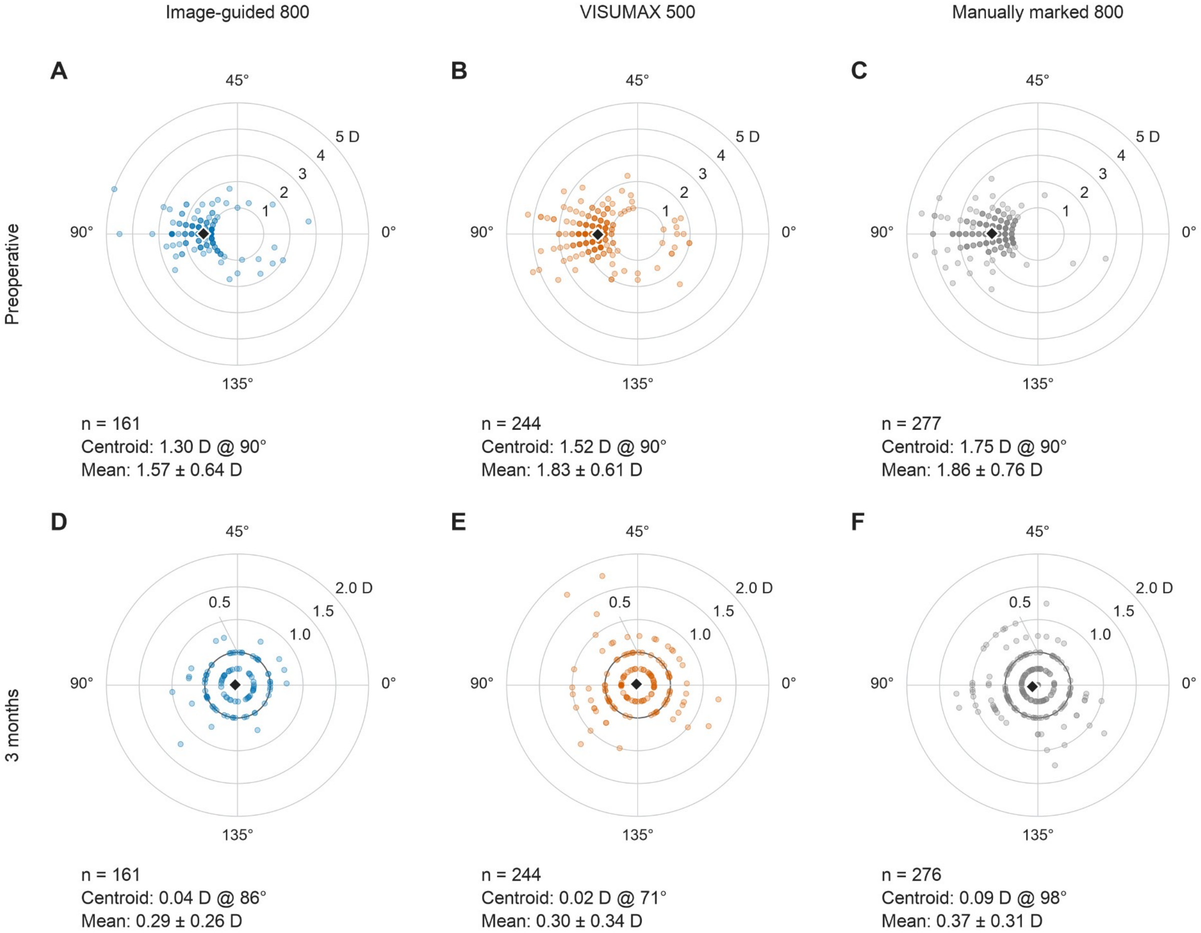



**SUPPLEMENTAL FIGURE 4.** Double-angle plots of refractive astigmatism before and 3 months after keratorefractive lenticule extraction. (A-C) Preoperative astigmatism in the image-guided VISUMAX 800 (A), uncompensated VISUMAX 500 (B), and manually marked VISUMAX 800 (C) groups. (D-F) Astigmatism at 3 months in the same groups; F shows 276 of the 277 manually marked eyes. Each point represents 1 eye, plotted at the magnitude of the manifest refractive cylinder and at twice its plus-cylinder axis; the rings indicate cylinder magnitude in diopters, and the darker ring in D-F marks 0.50 D. The diamond marks the centroid, and the mean ± standard deviation is that of the cylinder magnitude.
